# Adjusting for premorbid differences partly attenuates the association between traumatic brain injury and dementia: a prospective cohort study in UK Biobank

**DOI:** 10.64898/2026.12.14.26370409

**Authors:** Abdulaziz Alabdulsalam, Sarah West, Mia L. Kirkwood, Laura M. Lyall, Claire E. Hastie, Jordan Canning, Katie Robertson, Rona J. Strawbridge, Simon R. Cox, Jonathan J. Evans, William Stewart, Donald M. Lyall

## Abstract

**Background:** Traumatic brain injury (TBI) is consistently associated with later dementia. People who sustain TBI may differ from those who do not, before any injury. However, to date, little attention has been paid to the role that various demographic, lifestyle and wider health factors might contribute to an individual’s risk of TBI and, in turn, whether these might play a part in the reported association between TBI and dementia.

**Methods and findings:** In UK Biobank we tested 13 baseline sociodemographic, lifestyle, health, cognitive, personality and mental health variables as predictors of incident hospital-recorded TBI (ICD-10 codes), using Cox regressions individually adjusted for baseline age and sex, then a fully-adjusted multivariable model. Thereafter, in participants aged ≥55 years, we tested for association between pre-baseline TBI and incident all-cause dementia, before and after adjustment for the TBI predictors. Of 500,130 participants (mean age 56.5 years; 45.5% male), 5,895 (1.18%) had a hospital-recorded TBI during a median 13.6 years of follow-up. Most predictors increased TBI risk, and most of these were also dementia risk factors: deprivation, obesity, neuroticism, lower educational attainment, slower reaction time, cardiometabolic medication use and depression. The largest associations for TBI risk were for depression (hazard ratio [HR] 2.09, 95% CI 1.92-2.28), male sex (HR 1.49, 95% CI 1.41-1.57), cardiometabolic medication use (HR 1.48, 95% CI 1.40-1.56) and self-reported risk-taking (HR 1.25, 95% CI 1.18-1.33), all of which remained significant in the multivariable model (all P<0.001). Degree-level education was protective in males only (HR 0.77, 95% CI 0.71-0.83). Among older participants (≥55 years), 8,992/307,741 (2.92%) developed all-cause dementia. Pre-baseline TBI was associated with dementia (HR 2.00, 95% CI 1.57-2.54). However, adjustment for significant TBI predictors attenuated this to HR 1.68 (95% CI 1.22-2.32) - a 32% reduction. Limitations include hospital-based TBI ascertainment, which misses milder injuries, and a cohort that is healthier and less deprived than the general UK population.

**Conclusions:** These data suggest that approximately one-third of the excess dementia risk following TBI might be attributable to various demographic, lifestyle and wider health variables that are common risk factors for both TBI and dementia. Given this, studies exploring brain health after TBI should consider premorbid differences, which might also present targets for intervention.

**Author summary:** *Why was this study done?:*

- People who sustain a traumatic brain injury (TBI) have a higher later risk of dementia, which is generally interpreted as a later-life effect of the injury.
- If people who sustain TBI already differ from others before injury, in ways that also influence dementia risk, studies may overestimate the direct effect of TBI itself.

*What did the researchers do and find?:*

- In approximately 500,000 UK Biobank participants followed for a median of 13.6 years, we tested 13 baseline characteristics as predictors of later, hospital-recorded TBI.
- Depression, male sex, cardiometabolic medication use and self-reported risk-taking were the strongest predictors of TBI, and most predictors of TBI were also predictors of dementia.
- In participants aged ≥55 years, TBI prior to baseline was associated with approximately double the risk of dementia; adjusting for the predictors of TBI reduced this excess risk by around one-third.

*What do these findings mean?:*

- Part of the dementia risk seen after TBI was probably present before the injury, so studies of post-TBI outcomes should aim to account for pre-injury characteristics.
- The same characteristics identify groups in whom injury prevention could be targeted.
- UK Biobank may not generalize to the UK population at large; replication in more diverse cohorts - particularly including younger participants at baseline - may be informative.

## Introduction

Traumatic brain injury (TBI) is widely considered a risk factor for neurodegenerative disease, with around 3% of dementia in community said to be attributable to TBI[1]. To date, research into outcomes following injury typically assumes individuals with TBI are representative of the general population, with equivalent incidence of wider potential risk factors for neurodegenerative disease. However, if risk of TBI is associated with demographic, lifestyle or wider health factors that are common to risks for neurodegenerative disease, there is the very real prospect that conclusions regarding TBI-related outcomes might be subject to bias. In this context, there is a notable lack of study into risk factors for TBI[2]. One study of younger males (N=41,336) showed that deprivation, health-compromising behaviours and lower educational attainment increased TBI risk across ∼25 years follow-up[3]. Studies of risk factors for TBI are rare, relatively small in terms of participant numbers, and/or rely on self-reported histories rather than formal diagnoses[4][5]. There is therefore a need to better understand predictors of TBI and their potential contribution to the relationship between TBI and later life outcomes, including neurodegenerative disease [6]. It is possible in this context that premorbid differences leading to increased risk of TBI, may partly explain the association between TBI and subsequent conditions like dementia[6]. Here, we tested 13 sociodemographic, lifestyle, and wider general and mental health characteristics, many of them established dementia risk factors[1], as predictors of incident TBI in UK Biobank. Thereafter, we examined whether adjusting for these variables attenuated the association between TBI and subsequent risk of all-cause dementia.

## Methods

### Demographics

UK Biobank is a general population cohort of 502,359 participants recruited to 22 assessment centres between 2006-2010 [7]. Age at time of assessment was calculated relative to date of birth, and sex was self-reported. Townsend Deprivation Index was derived from postcode of residence. This provides an area-based measure of socioeconomic deprivation derived from aggregated data on car ownership, household overcrowding, owner occupation and unemployment. Higher scores reflect higher deprivation. Participants self-reported their highest educational attainment, which we binarized into college/university degree or not. This project was completed using UK Biobank application #17689.

### Cognitive

We examined tests included as part of the UK Biobank baseline cognitive assessment [8]. One of these was a task with thirteen logic/reasoning-type questions and a two-minute time limit labelled ‘fluid intelligence’, sometimes referred to as verbal-numerical reasoning. Pairs-matching (six-card version) was a visuospatial memory test, where participants were asked to memorise the positions of six card pairs, and then match them from memory while making as few errors as possible. Reaction time (RT) is a timed test of symbol matching. Higher scores on reasoning reflected better performance. Lower memory errors and RT reflect better performance. Pairs-matching and RT tests were natural log-transformed due to skewed distributions.

### Psychological

Neuroticism was assessed using the Eysenck Personality Inventory Neuroticism 12-point scale - Revised Short Form[9]. For risk-taking, participants were asked at baseline “Would you describe yourself as someone who takes risks? (Yes/no)”. Baseline depression was defined as self-reported depression at the baseline nurse interview or a hospital ICD-10 depression code (F32/F33) recorded at or before baseline[6].

### Lifestyle

Participants self-reported alcohol intake frequency on a 6-point ordinal scale from ‘never’ to ‘daily or almost daily’. We derived a dichotomous variable (‘regular drinkers vs. not’) of ‘daily or almost daily’ versus collated ‘three or four times a week’, ‘once or twice a week’, ‘one to three times a month’, ‘special occasions only’ and ‘never’. Participants were excluded from this variable if they reported having changed their alcohol intake due to health problems or doctor’s advice. Obesity was defined as a body mass index (BMI) of ≥30. Medication use, included as a proxy for cardiometabolic conditions, was self-reported at baseline as any cholesterol-lowering, antihypertensive or insulin medication versus none. We used medication rather than recorded diagnoses because it was ascertained in the same way for all participants at baseline, captures treated (and thus clinically recognised) hypertension, hypercholesterolaemia and diabetes without relying on hospital admission, and the medications themselves may affect risk of falls.

### TBI and dementia ascertainment

History of (narrow-band) TBI was based on 51 International Classification of Diseases, 10th Revision (ICD-10) hospital episode and admission (HES) record codes as described previously in an open-access paper [4]. Of these, ICD-10 codes S02.0, S02.1, S02.7-S02.9, S06 (all sub-codes) and S09.7-S09.9, recorded as a primary or secondary HES diagnosis, contributed TBI cases. Follow-up was censored at death, TBI incidence, or latest follow-up: 31st October 2022 for England, 31st May 2022 for Wales, or 31st August 2022 for Scotland.

All-cause dementia was ascertained based on the ‘first occurrences’ UK Biobank field which collates diagnoses from self-report, hospital primary/secondary, death contributory/primary and death-only records. The majority of cases were ascertained from hospital primary/secondary diagnoses rather than death data (https://biobank.ndph.ox.ac.uk/ukb/field.cgi?id=42019). Dementia diagnoses using these records have been validated externally[10]. Cases were only analysed if they occurred after baseline (the vast majority of instances). The definitions are described in detail in an open access document including classification codes (https://biobank.ndph.ox.ac.uk/ukb/refer.cgi?id=460). Similar to TBI, follow-up was censored at death, outcome (dementia) incidence or latest follow-up (as per above).

### Analyses

We used Cox regressions to test for associations between baseline risk factors versus incident TBI. We tested partially- and full-adjusted models. Partially adjusted controlled for sex and age in years at baseline. The fully adjusted model included all predictors simultaneously except reasoning, which was completed by only a subset of ∼150k participants at baseline. We report hazard ratios (HRs) and 95% confidence intervals (CI), and test for interactions between individual risk factors and sex, versus TBI. Cognitive tests were transformed into Z-scores i.e. where HR reflects a one standard deviation (SD) difference in that independent variable. We tested for inter-correlations between predictors using Pearson r (for continuous variables), point-biserial r (one dichotomous, one continuous) and Phi φ correlations (both dichotomous). Each range from -1 to 1.

To address the possibility that TBI ascertainment from HES may partly reflect differences in seeking healthcare, we conducted sensitivity analyses focusing on TBI as a contributory cause of death only. Each predictor (adjusted for age and sex) was tested versus death with TBI recorded on the death certificate as an underlying or contributory cause. We also tested whether the predictors associated with TBI (all those P < 0.05 in Table 1 except reasoning, due to lower N) attenuated the association between pre-baseline TBI and incident all-cause dementia in participants aged 55 years or over at baseline, excluding dementia diagnosed before or within one year of baseline, or within one year after TBI. Each risk factor was also tested individually versus dementia incidence, adjusted for age and sex. Stata v14 was used for analyses. Python 3.13 was used for Figure 1.

**Table 1:** associations between baseline individual differences, sociodemographics, and risk of incident traumatic brain injury, adjusted for age and sex.

| **Phenotype** | **HR** | **Lower 95% CI** | **Upper 95% CI** | **P-value** | **N** |
|---|---|---|---|---|---|
| Townsend index | 1.085 | 1.077 | 1.093 | <0.001 | 499506 |
| Regular alcohol yes/no | 1.112 | 1.046 | 1.183 | <0.001 | 480862 |
| Obesity yes/no | 1.161 | 1.096 | 1.230 | <0.001 | 494453 |
| Male Sex* | 1.487 | 1.412 | 1.565 | <0.001 | 500130 |
| Increasing age (years)** | 1.069 | 1.065 | 1.073 | <0.001 | 500130 |
| Neuroticism (0-12) | 1.052 | 1.043 | 1.061 | <0.001 | 399744 |
| College/university degree versus not | 0.845 | 0.797 | 0.896 | <0.001 | 494670 |
| Risk-taker (yes versus no) | 1.252 | 1.182 | 1.326 | <0.001 | 479807 |
| Log memory errors (per SD) | 1.019 | 0.993 | 1.046 | 0.149 | 495518 |
| Reasoning score (per SD) | 0.880 | 0.839 | 0.923 | <0.001 | 164682 |
| Log reaction time (per SD) | 1.157 | 1.128 | 1.186 | <0.001 | 494350 |
| Medication yes/no | 1.478 | 1.399 | 1.562 | <0.001 | 491586 |
| Depression yes/no | 2.093 | 1.924 | 2.277 | <0.001 | 500130 |

*Note*: sex\* is adjusted for age, and age\*\* is adjusted for sex. SD = standard deviation. HR = hazard ratio. CI = confidence interval.

**Figure 1:**
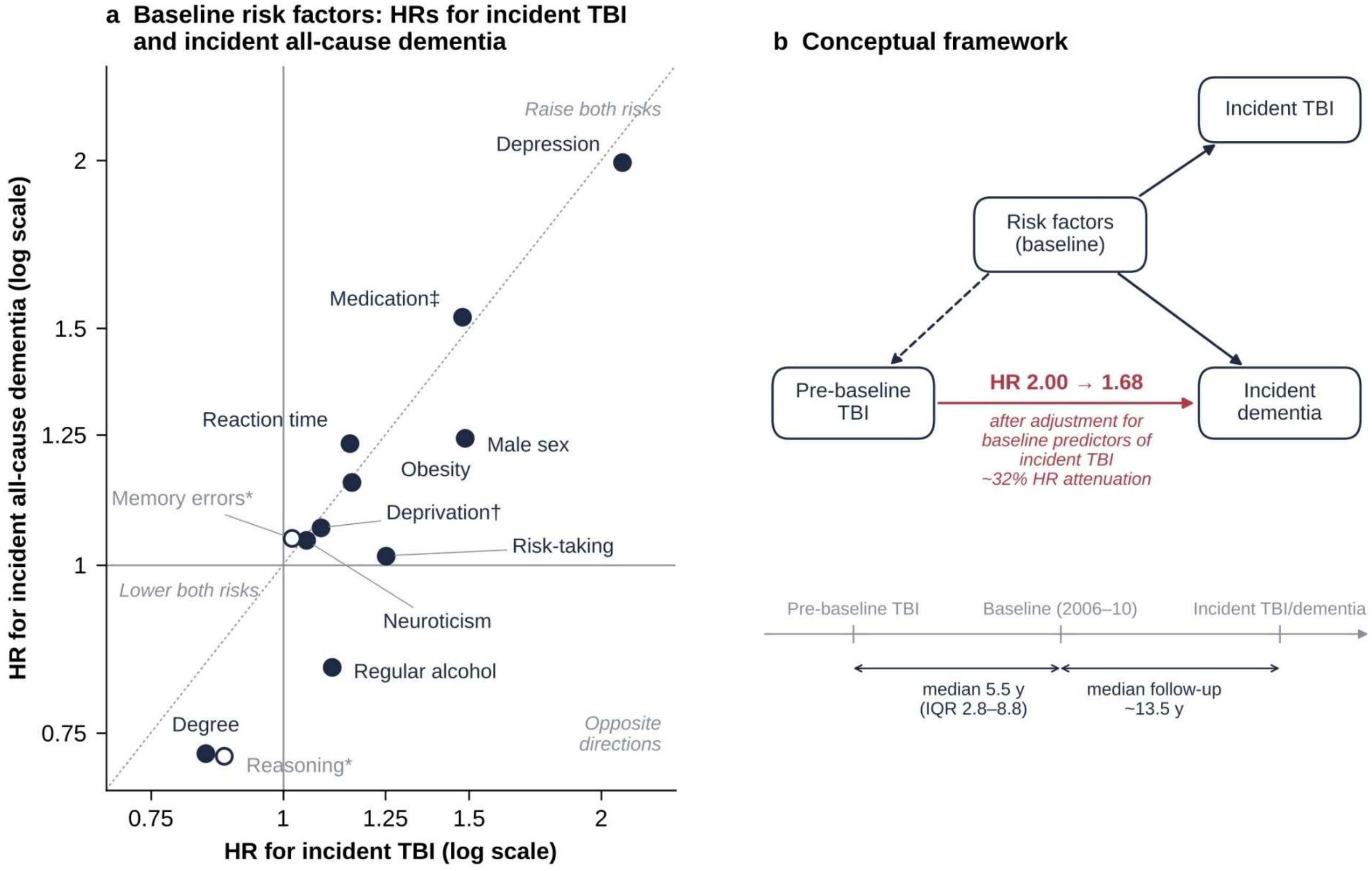
baseline risk factors for traumatic brain injury (TBI) and dementia, and their influence on the association between TBI and dementia. (a) Each baseline risk factor plotted by its hazard ratio (HR) for incident TBI (x-axis) against its HR for incident all-cause dementia (y-axis, participants aged ≥55 years), each adjusted for age and sex; both axes on a log scale. Filled points were included in the fully adjusted dementia model; open points (*) were not (memory errors did not predict TBI, and reasoning was completed by a subset). Cognitive measures are per standard deviation. (b) Conceptual framework. Baseline risk factors predicted incident TBI (post-baseline) and are inferred also to have preceded earlier (pre-baseline) TBI (dashed arrow). Adjusting the association between pre-baseline TBI and dementia for these predictors attenuates the hazard ratio from 2.00 (95% CI 1.57-2.54) to 1.68 (95% CI 1.22-2.32), a ∼32% reduction in excess hazard. This suggests that part of the association reflects pre-existing vulnerability that raises the risk of both TBI and dementia, rather than consequences of TBI alone. Note that baseline characteristics were measured after pre-baseline TBI, and some (e.g. depression, cognition) may have been influenced by it, so the attenuation may also partly reflect adjustment for post-injury change.

### Ethics statement

This secondary data analysis was conducted under the generic approval from the NHS National Research Ethics Service (approval letter dated 17th June 2011, ref. 11/NW/0382; UK Biobank project 17689). All participants provided written informed consent to UK Biobank.

## Results

### Descriptives

For TBI incidence analyses we excluded 2,229/502,359 (0.44%) of participants with ICD-10 ascertained TBI prior to baseline. Of the remaining 500,130, n=227,615 (45.5%) were male, with average age at baseline 56.53 years (SD = 8.09). Of these, 5,895 (1.18%) had subsequent incident ICD-10 defined TBI by the end of follow-up. Median follow-up was 13.64 years (range 0.01 to 16.66). Most risk factors significantly inter-correlated around 0.1 (S1 Table).

### Most variables predict incident TBI

After adjustment for age at baseline and sex, in individual analyses risk of incident TBI was higher in association with higher Townsend deprivation scores, regular alcohol intake, obesity, neuroticism, slower (log) RT, medication use and baseline depression (Table 1). Lower reasoning scores and lower educational attainment were associated with higher TBI risk. The largest HR was for depression (HR=2.09, 95% CI = 1.92-2.28).

### Sex-specific associations between deprivation, educational attainment and medication with TBI

Exploring the influence of sex on these associations revealed no interaction (lowest P = 0.369 for depression), other than for level of education (P = 0.001), Townsend (P<0.001) and medication use (P = 0.017). In males, risk of TBI among participants with degree level education was lower than among participants with no degree (HR = 0.77, 95% CI = 0.71-0.83, P <0.001). This relationship was not observed for female participants (HR = 0.96, 95% CI = 0.88-1.05, P=0.357). Lower socioeconomic status (as measured by Townsend deprivation index) was associated with increased risk in males (HR = 1.10, 95% CI = 1.09-1.11) compared to females (HR = 1.07, 95% CI = 1.05-1.08, both P<0.001). Medication use was associated with slightly higher risk of TBI in females (HR = 1.54, 95% CI = 1.42-1.68) versus males (HR = 1.43, 95% CI = 1.33-1.54, both P<0.001).

### Multivariable modelling

In a fully-adjusted model testing the association of all risk factors (except reasoning) with risk of TBI (N = 364,402; 3,941 events), associations for Townsend, regular alcohol intake, male sex, increased age (in years), higher neuroticism, self-reported risk-taking, slower (log) RT, medication use and depression survived at P ≤0.001, with the strongest associations observed for depression (HR = 1.75, 95% CI = 1.56-1.95), male sex (HR = 1.45, 95% CI = 1.36-1.55), medication use (HR = 1.35, 95% CI = 1.26-1.44) and self-reported risk taking (HR = 1.21, 95% CI = 1.13-1.29; all P<0.001) (S2 Table). Combining sex and risk-taking in the fully adjusted model, risk was lowest in female non-risk-takers (referent) and highest in male risk-takers (HR = 1.76, 95% CI = 1.61-1.92, P < 0.001), with male non-risk-takers (HR = 1.43, 95% CI = 1.33-1.55, P < 0.001) and female risk-takers (HR = 1.17, 95% CI = 1.04-1.31, P = 0.008) in between; unadjusted frequencies by sex and risk-taking are given in S3 Table.

### Death with TBI as a contributory factor (sensitivity analysis)

In total, 335 participants (0.07%) died with TBI recorded on their death certificate. Male sex, older baseline age, higher Townsend deprivation, regular alcohol intake, slower RT, medication use, depression and not having a degree were each significantly associated with death with TBI (HR range 1.09 to 2.44), but neuroticism and risk-taking were not (both P>0.10; S4 Table).

### Controlling for TBI risk factors attenuates the association between TBI and dementia

In participants aged ≥55 years, and free from dementia at baseline (excluding diagnoses within one year of baseline or of TBI), 8,992/307,741 (2.92%) developed dementia over a median 13.55 years follow-up. Most predictors were associated with all-cause dementia risk (Table 2). Adjusted for age at baseline and sex, pre-baseline TBI was associated with higher dementia risk (HR = 2.00, 95% CI = 1.57-2.54, P < 0.001). Additional adjustment for Townsend, alcohol intake, obesity, neuroticism, education, risk-taking, (log) RT, medication use and depression (i.e. predictors of TBI) attenuated this association by ∼32% (HR = 1.68, 95% CI = 1.22-2.32, P = 0.002; alternatively, a 25% reduction on the log-HR scale). As a further check, when we matched the sample sizes between models (to n=221,982), the age/sex-adjusted TBI association remained similar (HR = 1.91, 95% CI = 1.38-2.64, P<0.001, compared with HR = 2.00), i.e. most of the attenuation cannot be attributed to differences in model sample sizes.

**Table 2:** associations between baseline individual differences, sociodemographics, pre-baseline traumatic brain injury (TBI) and risk of incident all-cause dementia in participants aged ≥55 years at baseline, adjusted for age and sex.

| **Phenotype** | **HR** | **Lower 95% CI** | **Upper 95% CI** | **P-value** | **N** |
|---|---|---|---|---|---|
| Townsend index | 1.066 | 1.059 | 1.073 | <0.001 | 307448 |
| Regular alcohol yes/no | 0.839 | 0.796 | 0.884 | <0.001 | 295308 |
| Obesity yes/no | 1.153 | 1.100 | 1.209 | <0.001 | 304414 |
| Male sex* | 1.243 | 1.192 | 1.295 | <0.001 | 307741 |
| Increasing age (years)** | 1.221 | 1.214 | 1.228 | <0.001 | 307741 |
| Neuroticism (0-12) | 1.043 | 1.036 | 1.051 | <0.001 | 244013 |
| College/university degree versus not | 0.724 | 0.687 | 0.763 | <0.001 | 303977 |
| Risk-taker (yes versus no) | 1.016 | 0.966 | 1.068 | 0.531 | 296065 |
| Log memory errors (per SD) | 1.047 | 1.025 | 1.069 | <0.001 | 305181 |
| Reasoning score (per SD) | 0.721 | 0.690 | 0.754 | <0.001 | 102857 |
| Log reaction time (per SD) | 1.232 | 1.208 | 1.257 | <0.001 | 304024 |
| Medication yes/no | 1.530 | 1.466 | 1.597 | <0.001 | 303185 |
| Depression yes/no | 1.994 | 1.852 | 2.148 | <0.001 | 307741 |
| Pre-baseline TBI yes/no | 1.997 | 1.570 | 2.539 | <0.001 | 307741 |
| **Pre-baseline TBI, fully adjusted\*\*\*** | 1.681 | 1.217 | 2.324 | 0.002 | 221982 |

*Note*: participants with dementia before or within one year of baseline, or within one year after TBI, were excluded. Sex\* is adjusted for age, and age\*\* is adjusted for sex. \*\*\*Additionally adjusted for all predictors associated with TBI in Table 1 (Townsend, regular alcohol intake, obesity, neuroticism, degree, risk-taking, log reaction time, medication and depression); memory errors were not associated with TBI, and reasoning was completed by only a subset of participants. SD = standard deviation. HR = hazard ratio. CI = confidence intervals.

## Discussion

Leveraging prospective cohort data, we found that multiple demographic, lifestyle and wider health factors were associated with risk of incident TBI. The largest predictors at baseline were depression, which roughly doubled risk, male sex, cardiometabolic medication use (both ∼50% increase in risk), and self-reported risk taking (around 25% increased risk). These remained significant independent predictors in a multivariable model. There were also significant associations from obesity, slower reaction time, neuroticism, worse reasoning scores, regular alcohol intake, and deprivation. Many of these variables predict dementia, both in this dataset and by consensus[1]. TBI prior to baseline was associated with around a doubling of risk of incident all-cause dementia, in participants aged 55 or older at baseline. When we adjusted that association for predictors of TBI, it attenuated by around one-third. This suggests that at least some of the TBI/dementia association can be attributed to premorbid differences rather than entirely the TBI.

Our findings suggest several things. While studies usually correct for some differences (e.g. age, sex) in contrasting TBI and non-TBI groups, this underestimates other premorbid differences e.g. personality, cognition[11]. Baseline depression was the strongest single predictor here, consistent with prior evidence that depression predates TBI[6], and pre-injury differences extend beyond psychiatric illness to personality, aspects of cognitive health, and socioeconomic position. Public health campaigns may consider targeting subgroups (e.g. males with lower educational attainment). Our findings support TBI as a mediator between individual differences like midlife cognition, and later-life outcomes (e.g. dementia)[12]. Namely, that people with worse cognitive health are at higher risk of TBI, which itself is a risk factor for worse outcomes.

Broadly, the reported predictors point to two routes to TBI. The first is personality and individual differences, exemplified by self-reported risk-taking, which plausibly increases exposure to situations in which head injury occurs. The second is poorer health and frailty, indexed here by cardiometabolic medication use. Falls are the leading cause of TBI in mid-to-later life, and both the conditions treated and the treatments themselves are linked to falls: antihypertensive medication has been associated with serious fall injuries, including TBI, in older adults[13]; diabetes, particularly when insulin-treated, is associated with falls[14]. Evidence for statins is less consistent[15]. The second route overlaps clearly with established dementia risk factors, and so is directly relevant to confounding of the association between TBI and dementia.

We observed interaction between male/female sex, and educational attainment, on risk of TBI. Degree-level education was associated with 23% lower TBI risk in males but not in females, and the association with deprivation was slightly stronger in males. One plausible explanation is differential exposure rather than individual differences per se. In the age cohort analyzed here, males without a degree are perhaps more likely to work in manual occupations where injury - including falls - is more common, and males may be more exposed to interpersonal violence and injuries from contact sport, both established causes of TBI and themselves risk factors for poorer subsequent brain health[16]. Educational attainment may therefore partly index occupational and environmental exposure in males. In females, for whom TBI risk possibly arises more often from falls at home, education may therefore proxy less protection. Other explanations, e.g. sex differences in help-seeking after injury, are also possible.

TBI was ascertained from hospital records, and this has implications for interpretation. Hospital-coded TBI captures injuries that were severe enough, or of sufficient concern to the individual, to result in hospital attendance; milder injuries that were managed in primary care, or not presented at all, are missed. Some of the predictors we identify may therefore reflect the likelihood of being recorded with a TBI, as slightly distinct from the likelihood of actually sustaining one. The most pertinent instance may be neuroticism: People with higher neuroticism tend to report more symptoms and make greater use of health services[17,18], and the modest association we observed may partly reflect health-seeking rather than injury. Consistent with this, neuroticism was not associated with death where TBI is recorded on the death certificate - an outcome less dependent on help-seeking - whereas deprivation was, although the small number of deaths limits the generalizability of this observation. The direction and magnitude of this bias may not be the same for every predictor: if self-identified risk-takers, or males generally, are less likely to seek care after a head injury, their true risk may be underestimated rather than overestimated. We have previously shown that self-reported TBI histories are not consistently reliable when compared with hospital record[4], so neither source alone is likely to fully capture TBIs (of varying severity) in the population.

These findings have implications for the large literature on outcomes after TBI, and particularly neuropsychiatric outcomes like dementia. Most studies of the association between TBI and later outcomes compare people with and without a history of TBI, often adjusting for relatively sparse sociodemographic covariates. Several of the predictors identified here - depression, neuroticism, lower cognitive ability, cardiometabolic health (here proxied by medication use), socioeconomic deprivation and alcohol intake - are themselves established risk factors for those outcomes[1]. Where they are not measured, or are measured only after the injury, they are likely to confound the association and inflate the estimated (apparently direct) effect of TBI. This does not imply that TBI has no causal role; rather, that some of the excess risk observed after TBI was probably present beforehand. In these data, adjusting for the TBI predictors measured here (other than reasoning due to relatively low completion) attenuated the association between pre-baseline TBI and dementia by approximately 32% on the hazard scale or 25% on the log-scale, although a substantial association remained. Designs that better account for pre-injury differences include weighting or matching on detailed pre-injury characteristics; comparison of siblings discordant for TBI, and negative control outcomes that TBI could not plausibly cause. This observation here that head injury is not randomly distributed and has predictors that are themselves relevant to brain health, may extend to the increased risk of neurodegenerative disease seen in contact sportspeople [19–21]. Put simply, head injury probably does raise dementia risk, but some of the excess risk seen after head injury may reflect characteristics present beforehand (possibly including genetic factors) that independently raise the chances of both head injury and dementia. Cohorts with detailed pre-injury phenotyping and subsequent post-TBI follow-up, such as UK Biobank, make delineating these complex associations feasible.

This report and its associated data have limitations regarding generalizability[11]. Our study begins in middle-age; many TBIs occur earlier in life, when the leading causes (e.g. road traffic collisions, assault and sport) differ from the falls that predominate later, so the predictors identified here may not apply to younger populations. Our estimates may underestimate ‘real world’ magnitude, and the predictive utility of the risk factors investigated here probably vary across the lifespan. Self-reported ‘risk-taker’ identification is an ambiguous phenotype although it has shown correlations with worse health behaviours [22–24].

Although the relative differences we report were consistent across individual and multivariable models for some variables (e.g. medication) absolute risks of TBI remained modest. In that context, the predictors examined here are therefore potentially more suited to identifying groups in which prevention might be concentrated - for example, injury prevention messaging aimed at males who describe themselves as risk-takers - than to necessarily accurately predicting which individuals will sustain a TBI.

A large proportion of TBIs in mid-to-later life result from falls[25], and slower reaction time and poorer memory are recognized risk factors for falling[26]. The associations between cognitive measures and TBI may therefore partly reflect early, subclinical cognitive decline or frailty rather than stable individual differences[27], which would complicate the interpretation of TBI as a mediator between cognition and later-life outcomes. Relatedly, in the dementia analysis, baseline cognitive scores may themselves have been affected by TBI sustained before baseline, in which case adjusting for them would remove part of the effect of TBI rather than pre-injury confounding. However, in the UK Biobank imaging sub-study we previously found little evidence that a history of TBI influences these cognitive scores: neither self-reported nor hospital-recorded TBI was associated with reaction time, pairs-matching errors or fluid intelligence[4]. The association of slower reaction time with later TBI here is therefore more likely to reflect pre-injury differences than an effect of earlier TBI. The same caveat applies to depression, which is both a risk factor for and a consequence of TBI[6].

The multivariable model excluded reasoning, which was completed by a subset of participants, and was restricted to participants with complete data on the remaining predictors; these estimates may not generalize to the full cohort. Finally, UK Biobank participants are on average healthier and less socioeconomically deprived than the general UK population [11,28], so associations with deprivation in particular may be underestimated.

In conclusion, the strongest predictors of TBI were depression, cardiometabolic medication use, male sex and self-reported risk-taking. Studies comparing TBI/non-TBI groups may be overestimating the effect of TBI in isolation. This presents opportunity for targeted intervention. TBI probably mediates some of the association between lower cognitive ability and later-life outcomes. Many established dementia risk factors also predict TBI, and accounting for them significantly attenuated, but did not remove, the association between TBI and dementia.

## Data Availability

UK Biobank data are available to bona fide researchers on application (www.ukbiobank.ac.uk). Analysis code will be made available on Open Science Framework page (osf.io/user/s2hc7).

## Acknowledgments

We are grateful to UK Biobank participants and staff. Thank you to Linsey Ip (University of Glasgow) for administrative support.

## Data availability

UK Biobank data are available to bona fide researchers on application (www.ukbiobank.ac.uk). Analysis code will be made available on DML’s Open Science Framework page (osf.io/user/s2hc7).

## Supporting information

**S1 Table**. Inter-correlations between baseline predictors.

**S2 Table**. Fully adjusted multivariable model of baseline predictors (excluding reasoning) and incident traumatic brain injury.

**S3 Table**. Incident traumatic brain injury by sex and self-reported risk-taking, unadjusted frequencies.

**S4 Table**. Baseline predictors and death with narrow-band traumatic brain injury recorded as an underlying or contributory cause on the death certificate, adjusted for age and sex.

